# Evaluation of factors influencing surveillance for adverse events of special interest following coronavirus disease 2019 immunization in Kenya

**DOI:** 10.64898/2026.12.15.26370541

**Authors:** Winnie Okore, Samuel Sang, Allan Matano, Anila N AliSher, Karina A Top, Eunice Wangeci Kagucia, Alex Hinga

## Abstract

Adverse events of special interest (AESI) such as myocarditis, pericarditis, and thrombosis with thrombocytopenia syndrome have been associated with Coronavirus Disease 2019 (COVID-19) vaccines. The factors that influence the timely and systematic identification of AESIs in low- and middle-income countries (LMICs) are not well understood. The aim of this study was to explore the individual, community, organizational and policy factors that facilitate or impede AESI investigations in Kenya. We recruited participants with diverse socio-demographic backgrounds and experiences in adverse events surveillance in Kenya through a purposive sampling strategy. We conducted individual in-depth interviews (IDIs) with key informants (KIs) (n=5), and with participants (n=6) of a previous COVID-19 vaccine safety surveillance study. In addition, we facilitated focus group discussions (FGDs) (n=2), each involving eight participants, comprising research and health care staff with experience in adverse events investigation and clinical management. Data were analyzed thematically based on the socioecological model (SEM) to identify facilitators and barriers to AESI investigations in Kenya. Key facilitators of adverse event surveillance included the availability of a Pharmacovigilance Electronic Reporting System, health education, self-learning, virtual collaboration, and enhanced communications across institutions and levels of government. Key barriers included misinformation and myths, limited diagnostic capacity, inadequate data management systems, alternative medicine, lack of feedback mechanisms, and a shortage of healthcare workers trained in AESI recognition. Health worker training at the individual level is essential for timely and systematic investigation of AESI in Kenya and similar contexts. At the community level ongoing community engagement may help to build trust in healthcare institutions and to counter the deleterious effects of misinformation around vaccines and AESI investigations. At the organizational and policy levels, enhanced diagnostic capacity, improved data management, and strengthened feedback mechanisms, respectively, are needed to support a more effective adverse event surveillance system.

## Introduction

Vaccination was a key component of the global response to the Coronavirus Disease 2019 (COVID-19) pandemic and remains an important strategy for COVID-19 prevention and control [1]. However, COVID-19 vaccine coverage during the pandemic varied by region and population [2]. Regional coverage was lowest in Africa at 39% with coverage in Kenya being 27% contrasted with coverage of ≥65% in the rest of the world’s regions [3,4].

Adverse events following immunization (AEFIs) are unexpected and unfavorable medical events, such as disease, symptoms or abnormal laboratory findings, observed following vaccination but which are not necessarily causally linked to the usage of the vaccine. Adverse events of special interest (AESI) are a subset of pre-defined AEFI of scientific or medical concern that require enhanced monitoring to evaluate their potential causal association to vaccines, with any emerging safety signals requiring further confirmatory studies [5,6]. In high-income countries (HICs), safety monitoring detected certain safety signals for AESI including myocarditis, pericarditis, and thrombosis with thrombocytopenia syndrome (TTS) following COVID-19 vaccination, with subsequent studies confirming the associations [7–10].

Empirical studies conducted across sub-Saharan Africa, including Kenya, Burkina Faso, and Tanzania [11,12] and a systematic review of observational studies [13], showed that AEFIs and other concerns related to vaccine safety contributed to vaccine hesitancy and refusal. Therefore, robust vaccine safety surveillance is crucial for realizing the full benefits of immunization initiatives [14]. Moreover, the World Health Organization (WHO) recommends a swift response to vaccine safety signals to address misinformation, which is often spread through social media, and to build public trust in vaccines [15,16].

Most countries in sub-Saharan Africa depend on passive vaccine safety surveillance (PVSS) supplemented with infrequent active vaccine safety surveillance (AVSS) [17]. A review found that most AVSS programs evaluating safety of COVID-19 vaccines were conducted in HICs [18]. There is significant inequality between HICs and Low- and Middle-Income Countries (LMICs) in terms of skill, infrastructure, and other resources for producing evidence on immunization safety [18]. Also, vaccine safety monitoring plays a significant role in aiding timely diagnosis, investigation, and evaluation of AEFIs and AESIs to inform response and build trust in the healthcare system [19].

Despite the well-known benefits of safety surveillance, most LMICs lack robust vaccine safety surveillance systems [20,21]. The factors that influence the identification and evaluation of individuals with AEFIs in a timely and systematic manner within LMICs are not well understood. Furthermore, there is limited empirical evidence on the experiences and views of stakeholders involved in vaccine safety surveillance in LMICs. To generate insights into how surveillance for AEFI, including AESI, could be improved to better respond to vaccine safety concerns in Kenya, we conducted a study to determine the clinical, social, and structural-system factors that facilitate or impede timely and systematic identification, evaluation, and investigation of AEFIs. The Kenyan study is a site-specific study that was done in collaboration with Canadians and South Africans, more details on the study are in the multi-site publication [22].

## Materials and methods

### Study design and context

We collected and analyzed data using a qualitative description approach [23]. We conducted the study at the KEMRI-Wellcome Trust Research Programme (KWTRP) in Kilifi, Kenya. One participant was based in Nairobi County, Kenya’s capital city, while the remaining participants were based in Kilifi County. Kilifi County is one of the forty-seven semi-autonomous counties in Kenya’s devolved system of governance. Located along the Indian ocean coast of Kenya, it has a population of approximately 1.5 million, an overall literacy rate of 68% and prominent levels of multi-dimensional poverty affecting approximately 670,448 people [24–26].

### Sampling and recruitment

We aimed to recruit (n=23) study participants through a purposive sampling strategy to include individuals with knowledge, expertise, roles, or experience relevant for understanding surveillance of AEFI in Kenya. Participant enrollment started from 28th April to 4^th^ July 2025. Potential participants were approached through email, phone calls, and in-person meetings to inform them about the study and request their participation. These included: between three to five Key informants (KIs) representing individuals with expertise in vaccine safety surveillance, policymaking, pharmacovigilance, or vaccine safety research; six to twelve professionals, including health care workers, laboratory and research staff with experience in the clinical care of individuals with AEFI, vaccine safety surveillance, or long-term sample storage such as bio-banking; and six research participants of a previously-completed active COVID-19 vaccine safety monitoring study [17]. We aimed to conduct individual interviews with the KIs and to conduct in-depth interviews (IDIs) with past participants (PPs) of the active COVID-19 vaccine safety monitoring study. We also sought to facilitate focus group discussions (FGDs) with the health care and research stakeholders with each discussion aiming to involve between six and twelve individuals.

### Data collection

Interviews were conducted and FGDs facilitated by author Winnie Okore (WO) supported by Allan Matano (AM). Interviewees and focus group participants were asked about their experiences, challenges, and suggestions regarding AEFI surveillance and implementation. All the KIs were conducted in English. The FGDs and PPs interviews were conducted in English or Kiswahili depending on the preference of the study participants. The FGDs were primarily facilitated in English but participants occasionally used Kiswahili. Key informant interviews (KII) ranged between thirty-four minutes to one hour five minutes, IDIs ranged between twenty-seven to thirty-two minutes and FGDs took between one hour thirty-two minutes and one hour forty-one minutes. All interviews and discussions were conducted in person at the KWTRP campus or within the grounds of the Kilifi County Referral Hospital (KCRH) except for one virtual KII that was done through a secure cloud-based platform. All interviews and FGDs were audio recorded. Interview topics included experiences with AEFI surveillance, bio sampling practices, including facilitators and barriers to AEFI investigation.

Participant demographic information such as gender, experience, age, and profession was collected as shown in Table 1. A semi-structured interview guide was provided and used for all interviews and discussions with different versions tailored for the various groups. The guide was pilot tested prior to conducting the interviews and facilitating the discussions. Audio records were destroyed after transcription/translation.

**Table 1:** Participant demographics. Demographic information of all research participants

|  | **Gender** |  |  |  |  |  |
| **Participant Group** | **Male** | **Female** | **Experience in Role** | **Target participants** | **Data Collection Method** | **Total Participants** |
|---|---|---|---|---|---|---|
| **Key Informants** | 2 | 3 | 5-19 years | National pharmacovigilance, Clinical researcher, Vaccination in charge | Interview | 5 |
| **Focus group Discussants** | 9 | 7 | 5-20 years | Researchers and healthcare workers | Focus Group Discussion | 16 |
| **Past Research Participants** | 4 | 2 | 25-74 years (Age range) | Previous participants of COVID-19 vaccine cohort event monitoring (CEM) study | Interview | 6 |
| **Total** | 15 | 12 | N/A | N/A | N/A | 27 |

### Data analysis

Audio recordings were transcribed and translated to English as applicable by authors WO (A female Research Officer), who has a background in a Master of Science Degree (MSc) and AM (A male Clinician) with a Diploma, (Dip) and an ongoing Bachelor of Science Degree, (BSc) both are trained and possess experience in qualitative research. Prior to the study’s commencement, a relationship had been built during the duration of the parent study, and the participants comprehended the reasons for doing the research. Transcripts were uploaded into NVivo software (version 15) for analysis. The interview and focus group discussion data were analyzed using the framework analysis approach. This involved iterative development of a coding framework, where two interview transcripts were selected and independently coded by authors WO and AH and discussed with all authors to harmonize any differences. This led to the development of a harmonized codebook that was applied to all transcripts. After coding, the data were charted in NVivo software to identify similarities and differences across the study population. The data analysis process was both inductive (informed by empirical data collected) and deductive (drawing on the literature and guidelines).

Data analysis identified key themes around roles in AEFI surveillance and vaccine safety studies, COVID 19 testing and AEFI systems, resources, perspectives on consenting for data or sample collection and biobanking in AEFI surveillance, processes, facilitators and barriers for investigation in AEFI case identification, investigation, timely sample collection and reporting or data collection and recommendations for enhancing future vaccine safety monitoring. To further structure our analysis, we applied the social-ecological model [27] as an interpretive framework categorizing influences on AEFI investigation across individual, community, organizational, and policy levels. This model is a framework that investigates the varied and collaborative influences of individual and environmental elements that contribute to positive changes [27].

The qualitative rigor (validity and reliability) of this project was guaranteed through conformity to trustworthiness criteria which include assessments of credibility, transferability, dependability, and confirmability. Triangulation of multiple and various sources of data, collection methods, and participant groups was also essential to maintain qualitative methodological rigor. We used consolidated criteria for reporting qualitative studies (COREQ) for qualitative research reporting as shown in S1 checklist.

### Ethical considerations

This study received research and ethics clearance from the Kenya Medical Research Institute Scientific and Ethics Review Unit - KEMRI-SERU (Protocol No. 5133) and the Kenya National Commission for Science, Technology, and Innovation (NACOSTI) (License No. NACOSTI/P/25/417241). All participants provided informed written consent before data collection.

## Results

### Participant demographics

A total of twenty-seven respondents with diverse characteristics participated in this study, as indicated in table 1. Key informants’ professional experience ranged from 5 to 19 years, while research staff and healthcare workers’ experience ranged from 5 to 20 years. The age range of past research participants was 25 to 74 years.

### Perceived facilitators and barriers to AEFI reporting, investigation, surveillance, and biobanking

Results were categorized into the socioecological model framework across individual, community, organizational, and policy levels as shown in Table 2.

**Table 2:** Perceived facilitators and barriers to AEFI investigation, surveillance and biobanking.

| **Socioecological model level** | **Key themes** | **Facilitators (F) / Barriers (B)** | **Supporting quotes** |
|---|---|---|---|
| **Individual** | Health education | **F**: Health education to clients | “Health education or capacity building [among] the clients was an important aspect in making them come and seek, like report to us that they’ve experienced [adverse events].” (KI1) |
|  | Engagement | **F**: Enthusiasm and willingness to engage | “There was a lot of enthusiasm from the recipients. In case they had a serious illness [suspected AESI] that required follow-up… they were very cooperative.” (KI3) |
|  | Self-learning | **F**: Self-education | “People were reading about the vaccine. So even if it was not really an adverse effect, some of them were heightened.” (KI4) |
|  | Knowledge gaps | **B**: Literacy/education deficits | “Maybe lack of literacy or education on what to expect or maybe some would confuse them for other things, other health conditions that they were experiencing.” (KI1) |
|  | Healthcare provider behavior | **B**: Healthcare personnel are less likely to seek care | “Healthcare providers are a biased population… very few of them would have sought care.” (KI2) |
|  | Resistance to acknowledging adverse effects | **B**: Prevalent resistance to acknowledging adverse effects | “Somebody getting the vaccine has already envisioned or embodied the idea that the vaccine is going to help me... So, it's not the vaccine. It must be something else.” KI4 |
| **Interpersonal / Community** | Communication | **F**: Social media raised awareness | “Social media aspect, so they would see this is happening in other countries…and they would come back probably if they were feeling like they have experienced [adverse events].” (KI1) |
|  | Communication | **F**: Effective phone communication | “I was easily reachable by phone. Using the phone was the easiest way to be reached.” PP1 |
|  | Religious practices | **B**: Religious practices e.g. Muslim burials | “Some religions… like Muslims. Who would in case maybe a death occurred… bury within 24 hours so sometimes that would be a cold case.” (KI5) |
|  | Religious beliefs | **B**: Stigma and silence | “Religious beliefs… probably you wouldn't be bold enough to come out and say, I got vaccinated and I'm experiencing this.” (KI1) |
|  | Alternative medicine | **B**: Preference for secrecy in alternative medicine | “There’s a lot of alternative medicine… so people won’t say when they went for it… some who had symptoms of AESIs went for alternative medicine.” (KI2) |
|  | Misinformation | **B**: Myths and misinformation | “Misinformation… the vaccines were initially quite vilified… very difficult to disentangle what really is related to the vaccines.” (KI2) |
|  | Stigma/Fear | **B**: Stigma/Fear towards vaccination and mistrust regarding vaccines/COVID-19 | “Suspicion and mistrust... especially some people didn't trust the corona virus disease 2019 (COVID-19) vaccines by that time. So, if someone maybe had any reported any symptoms, whether it's related or not, sometimes they were attributed to a COVID-19 vaccine.” Researcher FGD1-P3<br>“During the initial surveillance for vaccine-related adverse events, stigma in the community affected participation. Health workers' protective gear raised fears... about the severity of the situation, leading to reluctance in consenting to sample collection.” Researcher FGD2-P8<br>“There was a time a patient would come to... and people would run away... and these are staffs who are trained to do that work, but the stigma and the fear about the disease [COVID-19]. So, everyone would say the lab people, this is their work and the lab people are very few. (HCW) FGD2-P4<br>“Employment, and a requirement for travel. ... because of the fear, that you won't open up that you are not vaccinated...then present a vaccination certificate. So, after that, you assume that you [the patient] are vaccinated, then you start evaluating these adverse events that the person is appearing in, they are associated with the vaccines, but there is no connection between them.” Researcher FGD2-P1 |
|  | Communication restrictions | **B**: Limits in communication | “They would call us, and I didn’t have the freedom to call them… postpone and call them to say I can’t make it.” PP2 |
|  | Misinformation | **B**: Misinformation and rumors | “All that talk made me afraid. There were so many rumors. Some people were even saying that others had died. That someone got the vaccine and then had a stroke things like that.” PP3<br>“As a research institute...I'll use the Swahili word they are ‘sucking out our blood for rituals and stuff’...So, you meet the myths and misconceptions...I say we collect samples even, let me say, five times.” Researcher FGD2-P8 |
| **Organizational** | System readiness | **F**: A designated pharmacovigilance focal person | “Having the pharmacovigilance focal person…representing the county. So, them alerting us [occasionally], that we're on the lookout” KI4 |
|  | Resource availability | **F**: Human resources and partnerships | “The human resource that we had… and also the partners that helped us… do some sensitization.” (KI3) |
|  | Vaccination cards | **F**: Vaccination cards | “Easy was people who had been vaccinated had identification, had [vaccination] cards on them. So, it was easier that time to know who got it and who didn't.” KI4 |
|  | Coordinated Investigation Teams | **F**: Organized investigation teams, | “The investigation teams are drawn from the county health management teams… organized to conduct investigation.” (KI5) |
|  | Data collection systems | **F**: Records clerks, trained staff | “There is a records clerk who is there, who is taking all the information, and also issuing out the card.” (HCW) FGD2-P7<br>“Someone at the county who actually trained us on that, on reporting them on the government system, reporting, actually entering the data, let me say entering the data in [an online portal].” Researcher FGD1-P3 |
|  | Standard operating procedures | **F:** Clear standard operating procedures (SOPs) | “Then we also have (SOPs) Standard Operating Procedures. Your SOPs need to be clear, if I get an adverse event, what should I do so that you get harmonized treatment of the participants and be able to identify the adverse events.” Researcher FGD1-P8 |
|  | Communication | **F:** Active communication channels | “We make sure our communication channel is active…when he's [the researcher] called by the participant, he's able to receive and respond to the participant immediately…constant communication with the participant” Researcher FGD1-P6 |
|  | Efficient follow up | **F**: Follow-up support | “The team was following me up through the phone. Through the phone. So, calling me and asking me, how do you feel since you got the injection…Do you feel this and this?” PP6 |
|  | Technology and infrastructure | **B**: Technology issues, lack of centralized databases, poor digital records, inadequate infrastructure | “We don’t have like a [sub-national] database… So, if they disappear and my computer gets hacked, everything will go with it.” (KI3)<br>“Technology issues ... But even if you go there and you are not able to have them reported, because of Internet issues.” (KI3)<br>“Not having an integrated … digitalized record system was a big challenge because you might see someone here and then they go for the same complaint at another facility. There's no coordination of what happened in another facility. So, we are not electronic, not then, not now.” (KI4)<br>“We didn't have a lot of systems in place, structures at our level.” (KI1) |
|  | Capacity | **B**: Resource constraints, diagnostic gaps, workload | “You have limited capacity for specialized tests.” (KI5)<br>“In terms of diagnostics, where we have limited resources and so you can't confirm the adverse event of special interest. A patient comes in; they have what you presume is a (DVT) deep venous thrombosis... and so they need to have a Doppler done. It is not done within…So it is a presumptive management” Researcher FGD1-P7<br>“I remember doing investigations, using my own resources…We don't have any good support towards this, even from both levels of government…there are no resources to be able to do the particular work.” (KI3)<br>“I think workload. So, there was a lot of work and we were [few of us]. People were off the grid, people who either tested positive or were exposed...So, we were always having a short number of hands on the ground.” (KI4) |
|  | Processes | **B**: Passive reporting, tracking difficulties, competing tasks | “Our system is mainly passive… we wait for the patients or the recipient of the vaccines to report these events themselves.… we end up missing a lot of them.” Researcher FGD2-P1<br>“Lost to follow up when you're not able to track the patient, the cases.” (KI5)<br>“The investigation teams of the counties, sub counties sometimes were not, you know, readily available to do the follow up because of competing tasks” (KI5) |
|  | Knowledge gaps | **B**: Limited awareness, lack of training, missed data points | “If the healthcare professionals are not aware of what they are supposed to be looking out for… it becomes difficult.” (KI5)<br>“We were in the lab, there was a schedule of receiving this sample from the participant, so sometimes we had missing data points, maybe the participant didn't come, or maybe he came later, so you missed that data point.” Researcher FGD1-P8<br>“So, nobody was talking to these recipients, telling them, if you feel this, this may be associated with the vaccine… you need to report. People didn't even know the reporting channels.” Researcher FGD2-P1 |
|  | Priorities | **B**: Focus on vaccination over AESIs | “The primary goal was to get everyone vaccinated… we hadn’t put so much emphasis on the AESI bit.” (KI1) |
|  | Fear | B: Fear of punitive measures | “The fear of punitive measures for the healthcare professionals…You know, like if I report probably, it [will] look like I'm the one who caused this adverse event” (KI1) |
|  | Patient capacity challenges | **B**: High patient volumes and staffing shortages | “Probably shortage of staff….is it the same person who is attending to the rest of the people, like the rest of the queue for the day, they are the same person who will wait [to] collect the samples for the adverse events, because that will then interfere with like prolong patient’s waiting time.” KI1 |
|  | Poor record-keeping | **B**: Poor record-keeping, data integrity issues, competing tasks | “Our record keeping is not very great…For real-life data for these people who are in the ward and had an AESI and then get discharged, the facility wouldn't even know where to start finding this person.” KI2<br>“We have people [walking] around with certificates, which show they've received everything, including the booster, yet it wasn't given in person.” (HCW) FGD2-P3<br>“The investigation teams of the counties, sub counties sometimes were not, you know, readily available to do the follow up because of competing tasks” (KI5) |
| **Policy** | Governance | **F**: Collaboration with the safety committee and regional partners, national advisory committee | “Having a very active National vaccine Safety Advisory Committee…with scientific evidence…causality assessment.” (KI5)<br>“We actually participated in the signal management processes with other four countries under the AUDA-NEPAD AU-3S…So whatever recommendations that were coming through this program, we were expected to implement it in country.” (KI5) |
|  | Systems | **F**: Online digital tracking systems (Chanjo and PvERs) | “The government instituted… [an online] system. It enabled us to track the vaccines.” (HCW) FGD1-P1<br>So, we have a web-based [platform], which is called the Pharmacovigilance electronic reporting system and then we also have a mobile based solution so you can find the same reporting forms on a mobile application... we also have a (USSD) Unstructured Supplementary Service Data code that they use, then now they're able to report to us what adverse events they are experiencing” (KI5) |
|  | Capacity building | **F**: Training, sensitization, signal management | “The Pharmacovigilance reporting system… awareness, training, signal management processes with the Safety Committee.” (KI5) |
|  | Integration | **B**: Parallel systems, disorganized data | “Parallel reporting… Chanjo and the regulatory authority system… disintegrated data…because, you're having it from different sources” (KI1) |
|  | Feedback | **B**: Lack of feedback mechanisms | “I don't remember getting feedback now from the board on whether this was an adverse event or maybe following up, so how is the patient, can we get their samples” (KI1) |
|  | Guidelines | **B**: Lack of MOH guidance on AESI case definitions | “There was also a challenge with the (MOH) Ministry of Health guidelines regarding how you could detect for the thrombosis and the myocarditis… So, you might find, as the lab department, you just can't initiate.” Researcher FDG2-P8 |

Abbreviations: KI: Key Informant, HCW: Health care worker, PP: Past participant, FGD: Focus Group Discussion, MOH: AESI*:* Adverse Event of Special Interest, AUDA NEPAD-AU-3S: African Union Development Agency-New Partnership for Africa's Development African Union Smart Safety Surveillance program, USSD: Unstructured Supplementary Service Data code- DVT: Deep venous thrombosis, SOPs: Standard Operating Procedures, COVID-19: Corona Virus Disease 2019

### Perceived <u>individual</u> level facilitators and barriers

KIs identified individual level facilitators that encouraged the reporting of adverse events and investigation. They felt that health education led to greater health awareness, which in turn increased the likelihood of individuals reporting adverse events following immunization.

*“Health education or capacity building the clients was an important aspect in making them come and seek, like report to us that they’ve experienced [adverse events].” (Key informant 1 [KI1])* In addition to health education by health care providers and public health officers, KIs felt that self-learning among individuals seeking COVID-19 vaccines may have contributed to treatment seeking and reporting of adverse events by individuals. Additionally, the willingness of community members to engage with health awareness campaigns may have facilitated follow-ups for serious illnesses (suspected AEFIs).

Perceived Barriers to AEFI reporting and investigation included lack of knowledge on vaccines and health among individuals, which made it difficult for the public to understand potential vaccine side effects.

> *“Maybe lack of literacy or education on what to expect or maybe some [community members] would confuse them [adverse events] for other things, other health conditions that they were experiencing.” (KI1)*

It was also reported that healthcare providers, who were the primary targets of initial COVID vaccines, were hesitant in reporting adverse events and seeking treatment. One KI mentioned that within the health sector there was a tendency to emphasize the benefits of vaccines and caution in discussing adverse events, as a response to public misinformation around vaccines.

#### Perceived <u>community</u> level facilitators and barriers

Engagement with social media and use of virtual platforms for collaboration were viewed as community level facilitators of AEFI reporting and investigations. KIs felt that social media played a significant role in raising awareness about COVID-19 and vaccines, and in encouraging individuals to share vaccine-related experiences. In addition, the use of other virtual platforms enhanced information sharing among healthcare providers.

> *“Social media aspect [For example in Twitter and Facebook among other online spaces], so they [the public] would see this is happening in other countries…and they would come back…” (KI1) “People started sharing a lot of information on virtual platforms at that time. So, if you had a suspicion…Okay. I think its vaccine related. Let’s do this…discussing on virtual platforms [Engaging a patient in the online space to determine an adverse event based on the symptoms experienced].” KI4*

Direct communication, particularly through phone follow-ups, facilitated patient-provider interactions with respect to AEFI monitoring, as illustrated in this comment by a past participant. *“I was easily reachable by phone. Using the phone was the easiest way to be reached.” (Past participant 1 [PP1])*

The use of alternative medicine for the management of AEFI was described as a key community level barrier to AEFI reporting. Participants expressed the view that vaccine recipients who relied on alternative medicine were unlikely to share their vaccination status with other community members, report AEFIs, or disclose their use of alternative medicine in managing AEFIs.

> *“There’s a lot of alternative medicine…so people won’t say when they went for it… some who had symptoms of AESIs went for alternative medicine.” (KI2)*

The fear and mistrust of healthcare settings, which worsened during the pandemic, may have reduced treatment seeking during the pandemic, further delaying, or preventing identification of AEFIs. Religious practices, particularly among Muslims, such as rapid burials, may have hindered comprehensive investigations into the possible association between vaccination and adverse events, including death.

> *“Some religions… like Muslims. Who would in case maybe a death occurred… bury within 24 hours so sometimes that would be a cold case [uninvestigated case].” (KI5)*

Healthcare workers and researchers felt that community stigma towards vaccination and mistrust regarding vaccines may have contributed to underreporting of symptoms and reluctance to seek medical assistance.

#### Perceived <u>organizational</u> facilitators and barriers

Study participants highlighted that support for human resources, such as an increase in number of staff, enhanced AEFI awareness and reporting. The presence of a records clerk responsible for collecting vaccination information and issuing vaccination cards to clients assisted in the identification of vaccinated individuals. Also, trained field workers contributed to efficient data collection. Effective communication practices, including morning handovers and designated pharmacovigilance focal persons, enhanced awareness of the need for AEFI surveillance.

> *“[We had a pharmacovigilance] focal person representing the county. So, them alerting us [occasionally], that we’re on the lookout.” KI*

*“We make sure our communication channel is active…when he’s [the researcher] called by the participant, he’s able to receive and respond to the participant immediately…constant communication with the participant” (Researcher Focus Group Discussion 1 Participant 6 [FGD1-P6])*

Investigation teams at the county and sub-county levels further enhanced coordination while Standard Operating Procedures (SOPs) also provided clear guidelines.

> *“Then we also have SOPs (Standard Operating Procedures). Your SOPs need to be clear, if I get an adverse event, what should I do so that you get harmonized treatment of the participants and be able to identify the adverse events.” Researcher FGD1-P8*

Past participants highlighted that an effective follow-up system and clear communication by researchers enabled efficient management of their concerns.

> *“The team was following me up through the phone… So, calling me and asking me, how do you feel since you got the injection… Do you feel this and this?” PP6*

Organizational level barriers included a focus on vaccination over AEFIs and heavy reliance on patient initiative over structured follow-up systems. In addition, lack of internet access, especially in remote areas, delayed reporting while insufficient support from government entities forced healthcare workers to use personal funds for case follow-ups. The absence of a synchronized sub-national database for health data meant that key information was at risk if personal devices were compromised. Many facilities lacked the capability or resources to conduct the necessary investigations for definitive diagnoses of AEFIs. Also, it was reported that inadequate systems for tracking patients needing follow-up care and high patient volumes during the pandemic were key barriers to AEFI investigation, as these participants highlighted.

> *“The primary goal was to get everyone vaccinated… we hadn’t put so much emphasis on the AESI bit.” (KI1)*
>
> *“I think workload. So, there was a lot of work and we were [few healthcare workers]. People were off the grid, people who either tested positive or were exposed…. So, we were always having a short number of hands on the ground.” (KI4)*

Staffing shortages meant that personnel were often tasked with managing both vaccinations and adverse event reporting, leading to inefficiencies.

> *“Probably shortage of staff…. is it the same person who is attending to the rest of the people, like the rest of the queue for the day, they are the same person who will wait [to] collect the samples… [this would] prolong [the] patient’s waiting time.” (KI1)*

Limited laboratory diagnostic capabilities and awareness due to insufficient resources and training among healthcare providers, laboratory personnel, as well as the public hindered accurate identification and reporting of adverse events.

> *“In terms of diagnostics, where we have limited resources and so you can’t confirm the adverse event of special interest…So it is a presumptive management” (Researcher FGD1-P7)*
>
> *“If the healthcare professionals are not aware of what they are supposed to be looking out for… it becomes difficult.” (KI5)*
>
> *“So, nobody was talking to these recipients, telling them, if you feel this, this may be associated with the vaccine…you need to report. People didn’t even know the reporting channels.” (Researcher FGD2-P1)*

Healthcare workers and researchers mentioned there were challenges with missing data points because the tracking system was passive and dependent on vaccine recipients reporting events.

> *“Our system is mainly passive… we wait for the patients or the recipient of the vaccines to report these events themselves.… we end up missing a lot of them.” (Researcher FGD2-P1)*

There were concerns about the accuracy of vaccination records, with reports of individuals holding certificates for vaccines they did not receive.

> *“We have people around with certificates, which show they’ve received everything [vaccines], including the booster, yet it wasn’t given in person.” (Healthcare worker Focus Group Discussion 2 Participant 3 [HCW FGD2-P3])*

The concerns of being held responsible for the origin of the AEFI were also mentioned as a barrier. *“The fear of punitive measures for the healthcare professionals…You know, like if I report probably, it [will] look like I’m the one who caused this adverse event.” (KI5)*

Lastly, insufficient resources limited the ability to conduct home visits for follow-up care, particularly for people in remote areas and the follow-up team.

> *“The follow-up issues [were] a big problem. I remember doing investigations, using my own resources, yeah, like going all the way to (place mentioned) to follow up someone in their home.” (KI3)*

#### Perceived <u>policy</u> level facilitators and barriers

From the perspective of KIs, the inclusion of a safety committee within the national pharmacovigilance AEFI review process and collaboration with regional partners under the African Union’s Smart Safety Surveillance Program improved vaccine safety monitoring through effective signal management.

> *“We actually participated in the signal management processes with other four countries under the African Union Development Agency - New Partnership for Africa’s Development African Union Smart Safety Surveillance program (AUDA-NEPAD AU-3S)…So whatever recommendations that were coming through this program, we were expected to implement it in country.” (KI5)*

The National Vaccine Safety Advisory Committee played a crucial role by reviewing adverse event cases and providing scientific expertise and recommendations. Healthcare workers and researchers highlighted that the existence of study-specific guidelines for investigating AEFI supported structured assessments. Training and sensitization on the Pharmacovigilance Electronic Reporting System (PvERs) ensured comprehensive data capture, regulatory compliance, and increased awareness among staff. Also, the online “Chanjo” platform enabled clients to create accounts for tracking vaccination records.

> *So, we have a web-based [platform], which is called the Pharmacovigilance electronic reporting system and then we also have a mobile based solution so you can find the same reporting forms on a mobile application… we also have a USSD (Unstructured Supplementary Service Data code) that they use, then now they’re able to report to us what adverse events they are experiencing.” (KI5)*

Policy level barriers included the absence of feedback mechanisms from the Pharmacy and Poisons Board regarding reported adverse events, which undermined patient reassurance and their understanding of potential vaccine links.

> *“I don’t remember getting feedback now from the board on whether this was an adverse event or maybe following up, so how is the patient, can we get their samples?” (KI1)*
>
> *“It would be interesting to know…were they (Pharmacy and Poisons Board) overwhelmed with that data or did they just ignore them…we personally put in a lot of data every month, the system is not robust…. I think you need a system that’s a little bit responsive…rather than you feeling like you’re throwing things into a black hole.” (KI2)*

Moreover, the lack of integration in reporting systems created challenges, as there were parallel and separate systems for vaccine coordination and for adverse event reporting, which led to disorganized data and difficulties in consolidating essential information for effective monitoring. One researcher highlighted the unclear guidelines from the Ministry of Health regarding the detection of specific adverse events, which hindered the effective capture and management of these complications.

> *“There was also a challenge with the Ministry of Health (MOH) guidelines regarding how you could detect for …myocarditis… So, you might find, as the lab department, you just can’t initiate.” (Researcher FDG2-P8)*

## Discussion

In this study, we explored the views and experiences of health care, community, and research stakeholders on facilitators and barriers of reporting adverse events following immunization with COVID-19 vaccines in Kenya. Key facilitators included health education and awareness (individual level), virtual collaboration (community level), enhanced communication across institutions and levels of government (organizational level), and the availability of an AEFI reporting system, i.e., PvERs (policy level). Important barriers to AEFI reporting included limited diagnostic capacity, healthcare worker shortage, and fragmented data management systems (organizational level), misinformation (community level), and lack of feedback mechanisms (policy level). In the following, we discuss our empirical findings against the current literature on vaccine safety monitoring and surveillance. The study also makes recommendations for improving AEFI reporting in Kenya and similar settings.

Electronic reporting tools and digital systems, such as mobile applications and centralized databases, can improve AEFI reporting completeness, timeliness, and accessibility, particularly when they are integrated with national pharmacovigilance structures [5,28,29]. For example, the Med Safety Application in South Africa and the Canadian Adverse Events Following Immunization Surveillance System (CAEFISS) online digital tracking systems, were shown to facilitate AEFI reporting [5,30,31]. Furthermore, regional initiatives under the AU-3S programme have demonstrated the value of digital systems in supporting real-time data capture and signal detection [5,32,33]. Similarly, participants in this study highlighted that national electronic data collection and reporting systems such as Chanjo and PvERs, respectively, were key enablers of AEFI surveillance in Kenya. Beyond improving data capture, our findings suggest that these systems also facilitate collaboration and information-sharing across administrative levels, underscoring their broader role in strengthening health system responsiveness [33]. Furthermore, evidence across diverse settings in South Africa, Nigeria, Iraq and Albania demonstrates that digital AEFI systems improves timely reporting per 100,000 vaccines administered or doses distributed as well as the ability to detect safety signals for example for AESI particularly when integrated with national pharmacovigilance structures rather than operating as stand-alone tools [5,28,31,34]. Furthermore, this enhanced timely reporting and tracking of AESI in the Kenyan context.

Training of health care staff on AEFIs, accompanied by evaluation of the training, is an important facilitator of AEFI reporting [35]. For instance, a quantitative study in China reported that healthcare providers demonstrated improved reporting attitudes following training, while in urban Bangladesh, training was associated with increased weekly AEFI reports and improved reporting timeliness [36,37]. The convergence between our findings and prior studies suggests that training health care staff on AEFIs is a facilitator and a foundational requirement for functional pharmacovigilance systems. These findings across diverse contexts indicate that training shapes reporting confidence and perceived accountability, and that it has broader behavioral impact beyond knowledge gains for health care staff. These findings imply that improving AEFI surveillance in Kenya and other settings needs more training and sensitization of healthcare workers on AEFIs and vaccine safety. Future research should focus on evaluating the effectiveness of training materials and methodologies [35].

Other strategies that have been used to enhance vaccine safety surveillance in Africa include collaborations among safety and national vaccine committees, public sensitization, and provision of vaccines [31,38]. The AU-3S program was launched in Ghana, Ethiopia, Kenya, Nigeria, and South Africa in 2020 to strengthen COVID-19 vaccine safety surveillance. In its pilot phase, the program focused on building a multi-country network of safety experts and building national capacities for signal detection and management [33]. For instance, the Kenya NVSAC supports causality assessments, signal management, and recommendations-making, and was highlighted by participants in this study as an asset in AEFI identification, reporting, and investigations. Our findings suggest that strengthening and institutionalizing national vaccine safety committees, such as NVSAC, can play a critical role in improving AEFI surveillance in similar contexts. The experiences from the AU-3S pilot countries further demonstrate the value of coordinated regional safety surveillance systems, in strengthening vaccine pharmacovigilance capacity [30,38]. Currently AU-3S has expanded to 21 member countries and broadened its scope to priority diseases such as Human Immunodeficiency Virus/Acquired Immunodeficiency Syndrome (HIV/AIDS), tuberculosis, malaria, and polio in addition to COVID-19 as well as emerging threats and emergencies that comprises tracking mpox vaccines/therapeutics among others [39,40].

Despite ongoing efforts to improve AEFI identification, investigation, and reporting, barriers remain at all levels. As the participants in this study highlighted, health care workers and the public may lack information and awareness about AEFIs [20], which could prevent care-seeking for and reporting of AEFIs. At the community level, important barriers include inaccessibility of health care facilities, lack of community engagement, disinformation and mistrust of vaccines created through social media [29,34,41]. In addition, to these community-level barriers, our findings highlight that the use of traditional healers and cultural practices around burials prevent the timely identification, investigation, and reporting of AEFIs.

Organizational and policy level barriers to AEFI identification and reporting have been described in other studies, these barriers include poor infrastructure, high staff turnover, time and financial constraints, high workload, weak referral systems, lack of feedback mechanisms from regulatory bodies on reported AEFIs and poor governance and leadership practices [20,21,29]. Our study provides additional empirical evidence on these organizational and policy level barriers. Most of these barriers emanate from under-resourcing of vaccine safety surveillance systems, lack of clear guidelines and guidance, and poor management practices such as the regulatory agencies not providing feedback mechanisms on reported AEFIs. These findings suggest that strengthening AEFI surveillance in Kenya and similar contexts will need sustained investments in health system capacity, infrastructure, and reliable financing mechanisms as valuable methods in strengthening pharmacovigilance systems and improving vaccine safety monitoring. Establishing clear and consistent feedback mechanisms between regulatory authorities, healthcare workers, and members of the public experiencing AEFIs may enhance motivation, confidence, and continued participation in AEFI reporting. Furthermore, strengthening the dissemination of standardized AESI guidelines may improve health care staff ability to identify, manage, and report vaccine-related adverse events effectively.

### Limitations

A key limitation of this study is that it was highly context-specific and may not be transferable outside of Kenyan context or to more urban contexts or routine vaccine programs. Some of the challenges were recruiting participants with a diversity of views and experiences of AEFI identification and investigation in the context of the COVID-19 pandemic. However, this study provides empirical evidence and insights that might be useful in informing AEFI investigations in Kilifi Kenya and similar contexts.

## Conclusion

Timely and systematic identification and investigation of AEFI in Kenya is influenced by interconnected factors operating at the individual, community, organizational and policy levels. Our study adds to a growing body of work that outlines the barriers and facilitators of AEFI identification and investigations particularly in low-resource settings. This work informs recommendations for interventions for strengthening AEFI and related vaccine safety identification, investigations, and reporting. At the individual level, it is critical to enhance health workers’ knowledge and awareness of AEFIs through continuous, targeted, and effective training. Sustained community engagement and context-sensitive communication is likely to build community trust in health systems and counter the deleterious effects of misinformation around vaccines and AEFI investigations. At the organizational and policy levels, there is a need to enhance AEFI diagnostic capacities, continue to invest in electronic and digital tools, develop clear AEFI management guidelines, and strengthen feedback mechanisms.

## Data Availability

All data underlying the findings of the study have been included in the manuscript in a table.

## Acknowledgements

The authors express their profound gratitude to all study participants who shared their views and experiences with the study team on facilitators, barriers, and recommendations to report adverse events.

## Supporting information

S1 Checklist. Completed COREQ checklist (DOCX)

